# A mathematical model of patient symptom severity dynamics in head and neck cancer treated with radiotherapy

**DOI:** 10.64898/2026.12.14.26370436

**Authors:** Daniel James Glazar, Niema B. Razavian, Renee Brady-Nicholls

## Abstract

1

**Background:** Radiotherapy (RT) is a localized therapy used to treat approximately 50% of all cancer patients and 75% of head and neck cancer (HNC) patients. Despite tumor response to RT, off-target effects to surrounding organs at risk (OAR) can result in toxicities that exacerbate patient symptoms and necessitate interventions such as feeding tubes. Van den Bosch, *et al*. have previously characterized toxicity and quality-of-life time profiles of HNC patients treated with RT. They observed: 1) a transient reduction in a subset of symptoms for 1–2 weeks after the start of RT, followed by 2) an acute exacerbation throughout the rest of RT, followed by 3) a long-term relaxation to 4) at-or-below baseline levels.

**Purpose:** In this study, we seek to develop a mathematical model to recapitulate these dynamics and test alternative dosing and fractionation regimens *in silico*.

**Methods:** We calibrated an ordinal proportional hazards logistic model with time-varying covariates (normal tissue damage and repair kinetics, tumor size dynamics) to published population-level oral pain and dysphagia intensity dynamics. We then explored the effects of baseline tumor size, tumor growth rate, and alternative fractionation regimens on symptom dynamics.

**Results:** While the model recapitulated the features of the population-level symptom intensity profiles, it was unable to quantitatively capture the precise amount of the transient reduction in the first half of RT. Patients with large tumors were found to experience acute relief of symptoms. Furthermore, patients with fast growing tumors were found to experience symptom exacerbation upon recurrence. We found alternative fractionation exacerbated acute symptoms with negligible impact on long-term symptoms. Furthermore, whereas hyper-fractionation delayed time to tumor recurrence (TTR), accelerated fractionation had negligible impact on TTR. Finally, all of the aforementioned results were robust to normal tissue repair rate non-identifiability.

**Conclusions:** Overall, the model presented here was able to serve as a platform to interrogate the effects of fractionation on subgroups of patients with heterogeneous baseline tumor size and tumor growth rate. We envision that future iterations of the model can be used as a tool for radiation oncologists to optimize RT to maximize tumor response while minimizing patient symptom burden.

## 2 Introduction

Radiotherapy (RT) is an effective oncologic treatment that is used to treat approximately 50% of all cancer patients^1^ and 75% of head and neck cancer (HNC) patients.^2^ Despite its utility, off-target effects are common within and adjacent to the RT field. The resulting damage to normal healthy tissues exacerbates patient symptoms and causes treatment-related adverse events (trAE) that impact patients’ quality of life. For example, in patients with HNCs treatment of the oral cavity and buccal mucosa is associated with oral pain, while irradiation of the oral cavity and superior pharyngeal constrictor muscle (sPCM) is associated with dysphagia. These symptoms can in turn result in significant weight loss that requires feeding tube insertion.^3,4^

To measure trAEs, the US National Cancer Institute (NCI) has developed the Common Terminology Criteria for Adverse Events (CTCAE) for clinicians. Unfortunately, these reports often lack reliability^5^ and underestimate patient symptoms.^6–8^ Consequently, the patient-reported outcomes (PRO) version of the CTCAE (PRO-CTCAE) was developed to more directly assess patient symptoms.^9,10^ Other PRO instruments have been subsequently developed to measure general (e.g., FACT-G,^11^ EORTC-QLQ-C30^12^) as well as disease-specific (e.g., FACT-HN^13^, EORTC-QLQ-HN43^14^) and treatment-specific (e.g., FACT-HN-RAD^15^) symptoms.

Van den Bosch, *et al*. have previously characterized toxicity and quality-of-life time profiles of HNC patients treated with RT.^16^ They observed: 1) a transient reduction in a subset of symptoms for 1–2 weeks after the start of RT, followed by 2) an acute exacerbation throughout the rest of RT, followed by 3) a long-term relaxation to 4) at-or-below baseline levels. In this study, we seek to develop a mathematical model to recapitulate these dynamics and test alternative dosing and fractionation regimens *in silico*.

As a baseline, we leverage the classic Lyman-Kutcher-Burman (LKB) model, which is essentially a probit regression on the equivalent uniform dose (EUD) delivered to a single organ at risk (OAR) and outputs normal tissue complication probability (NTCP).^17,18^ This model has been augmented to include relationships between individual OARs and symptoms.^3,4^ Furthermore, ordinal logistic regression has been employed to account for graded PRO responses (e.g., none vs. mild vs. moderate vs. severe).^19^

Building on these developments, in this study we model symptom dynamics by incorporating time-varying covariates. Rather than EUD to OARs as covariates, we use normal tissue damage and repair kinetics. Furthermore, to account for the initial reduction in symptoms and relaxation to below baseline levels, we include tumor size as a time-varying covariate and account for patient dropout. We fit the model to previously published population-level oral pain and dysphagia dynamics from 398 patients with suprahyoideal HNCs. Finally, we explore the effects of baseline tumor size, tumor growth rate, and alternative fractionation regimens on symptom dynamics.

## 3 Materials & methods

### 3.1 Symptom severity dynamics: Proportional odds model

We model symptom severity probability distribution dynamics using an ordinal proportional odds logistic model with time-varying covariates:

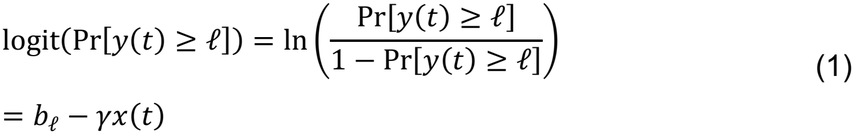

for symptom severity level *ℓ*, ranging from 0 (symptom absence) to *L* − 1 (severe symptom), for *L* symptom severity levels. *b*_*ℓ*_ are thresholds between states with −∞ = *b*_0_ ≤ ⋯ ≤ *b*_*L*_ = ∞. Furthermore, *γ* is a vector of effect sizes of time-varying covariates *x*(*t*), including normal tissue damage *NTD*_1_(*t*), …, *NTD*_*M*_ (*t*) for *M* OARs and tumor size *TS*(*t*). The probability *P*_*ℓ*_(*t*) of severity level *ℓ* at time *t* can then be written explicitly:

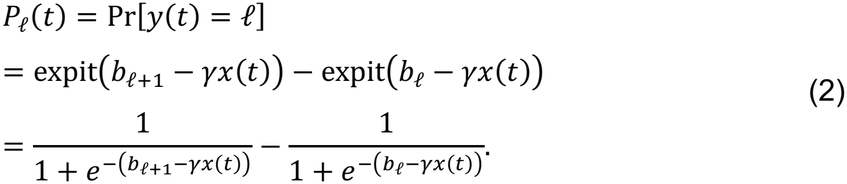

The expected symptom score *S*(*t*), ranging from 0 to 100, can then be inferred as:

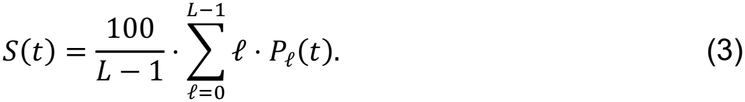

### 3.2 Normal tissue damage and repair kinetics

Taking inspiration from the field of pharmacokinetics, we model normal tissue damage kinetics *NTD*_*m*_(*t*) in terms relative to the physical dose *d*_*m*_(*t*) delivered to the normal tissue of interest *m* at time *t* with scaling factor *c*_*m*_ [Gy^-1^]. The normal tissue then repairs the damage at first-order rate *r*_*m*_ [day^-1^].

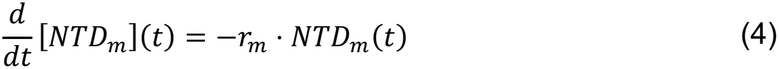

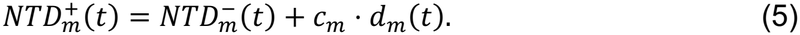

Solving Equations 4–5 explicitly then gives us

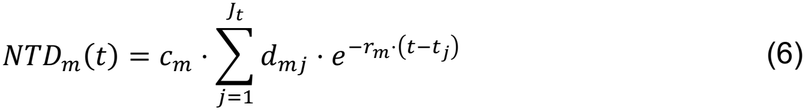

for *J*_*t*_ fractions up to time *t*. Finally, assuming constant dose per fraction *d*_*k*_, we can simplify the above equation:

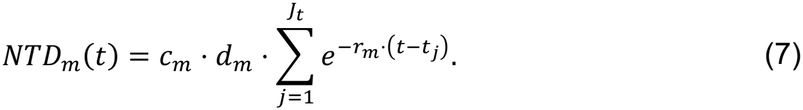

#### 3.2.1 Non-identifiability: Permutation of normal tissue repair rates

The total effect of normal tissue damage across all *M* OARs implicated in a given symptom (cf. Equation 1) is then

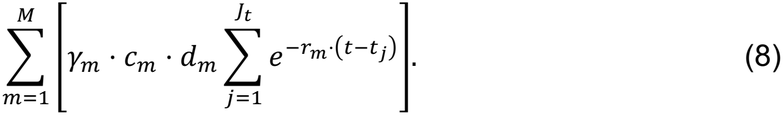

For example, the effect of a single dose (without loss of generality, *t*_1_ = 0) to two OARs (*M* = 2) is given as

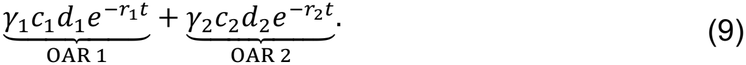

Since *c*_*m*_ and *d*_*m*_ are fixed for *m* ∈ {1, …, *M*}, Expression 9 can also be written as

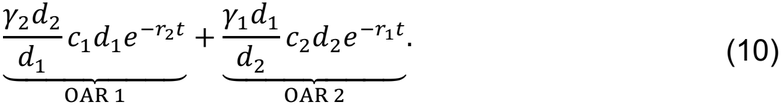

Therefore, the normal tissue repair rates *r*_*m*_ and NTD coefficients *γ*_*m*_ can only be uniquely identified up to permutations of OARs. In fact, there are *M*! permutations of *M* OARs. In order to uniquely identify *r*_*m*_ and *γ*_*m*_ for a single symptom, an ordering of *r*_1_ < ⋯ < *r*_*m*_ will need to be established (e.g., from expert knowledge). Alternatively, multiple symptoms with non-disjoint and non-identical implicated OARs may help to uniquely identify *r*_*m*_ and *γ*_*m*_.

### 3.3 Tumor size dynamics

We model tumor size (diameter) dynamics *TS*(*t*) using the classical linear-quadratic (LQ) dose-response model^20^ with exponential growth:

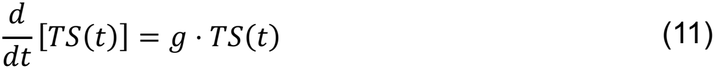

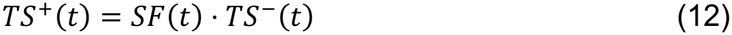

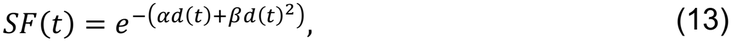

where *g* is the tumor growth rate [day^-1^]; *SF*(*t*) is the tumor survival fraction upon administration of radiation dose at time *t*; *α, β* are radiosensitivity parameters [Gy^-1^, Gy^-2^]; *d*(*t*) is the radiation dose [Gy] delivered to the tumor at time *t*; and *TS*^−^ (*t*), *TS*^+^ (*t*) are tumor size immediately before and after administration of radiation at time *t*, respectively. Solving Equations 11–13 explicitly then gives us

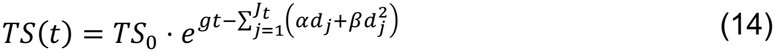

for *J*_*t*_ fractions up to time *t*. Finally, assuming constant dose per fraction *d*, we can simplify the above equation:

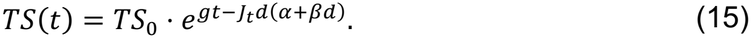

### 3.4 Time-to-recurrence

To account for patient dropout, we assume that patients drop out upon recurrence. Here, we set a tumor size threshold *TS*_recur_ = 1 cm above which the tumor regrowth is detected. Following Equation 14, TTR can be solved analytically as:

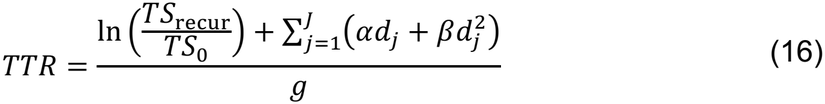

for *J* fractions. Finally, assuming constant dose per fraction *d*, we can simplify the above equation:

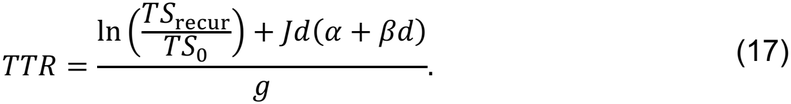

### 3.5 Inter-patient heterogeneity: baseline tumor size & growth rate mixed effects

Finally, to account for inter-patient heterogeneity, we model tumor size parameters *TS*_0_, *g* using mixed effects:

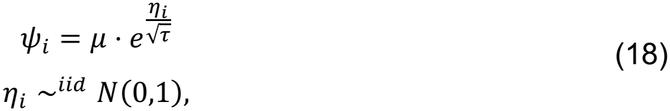

where *ψ*_*i*_ is the patient-specific parameter value, *μ* is the typical value, *τ* is the precision (reciprocal of variance), and *η*_*i*_ is the random effect for patient *i*. We hypothesize that tumor size at baseline *TS*_0_ and tumor growth rate *g* have greater non-negligible variability between patients. By contrast, we assume that tumor response (*α, β*) and normal tissue damage and repair (*c, r*) have negligible variability between patients.

### 3.6 Data analysis

#### 3.6.1 Published population data

Data motivating this work come from a prospective study of 859 HNC patients treated with RT between 2007 and 2017.^16^ In this study, patients with early larynx, infrahyoideal, or suprahyoideal cancers received 70 Gy in 2 Gy fractions (with or without concurrent systemic therapy) delivered through modern radiotherapy techniques (intensity-modulated radiation therapy (IMRT) or volumetric-modulated arc therapy (VMAT)). Patients completed the European Organization for Research and Treatment of Cancer (EORTC) Quality of Life Questionnaire–Head and Neck Cancer module (QLQ-HN35) at regular intervals during and up to 5 years after treatment.

For this study, we focused our attention on two treatment-related toxicities that were elevated in the patients with suprahyoideal (oropharynx, oral cavity, nasopharynx; N=398) HNCs: oral pain and dysphagia. Both symptoms were measured on the EORTC QLQ-HN35 scale and are associated with RT dose delivered to specific organs at risk (OAR):^3,4^ oral pain (often due to mucositis) with the buccal mucosa and oral cavity; dysphagia with the oral cavity and sPCM. Additionally, tumor size has been implicated in oral pain.

Oral pain and dysphagia scores were discretized onto a 4-point Likert scale (none, mild, moderate, severe). Symptom severity scores ranged from 0 (none) to 100 (severe). At the population level, scores demonstrate: 1) a transient reduction of a subset of symptoms for 1–2 weeks after start of RT, followed by 2) an acute exacerbation of symptoms until the end of RT, followed by 3) a long-term relaxation of symptoms to 4) at-or-below baseline levels.

#### 3.6.2 Parameter estimation

To simplify estimation of model parameters, we fixed tumor radiosensitivity parameters *α* = 0.09 Gy^-1^, *β* = 0.009 Gy^-2^ consistent with the literature.^21^ We estimate the rest of the model parameters using Bayesian inference by sampling the posterior distribution using HMC-NUTS implemented in Stan.^22^ The posterior is composed of a likelihood and a prior. The likelihood of the observed number of patients 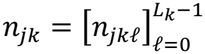 at timepoint *j* for symptom *k* with severity levels *ℓ* = {0, …, *L*_*k*_ − 1} is given by the multinomial distribution:

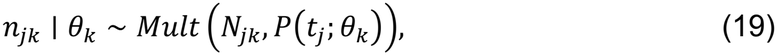

where 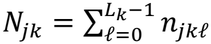 is the total number of patients; and *P*(*t*_*j*_; *θ*_*k*_) are the model-predicted probabilities (Equation 2) after accounting for patient dropout due to recurrence with parameters *θ*_*k*_.

The distribution of tumor size at baseline can be estimated using the reported number of patients with T stage ≤2 (*n*_*T*≤2_). The criterion for T stage 3 is 4 cm diameter.^23^ Thus, for *N* patients the likelihood of *n*_*T*≤2_ is:

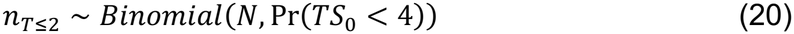

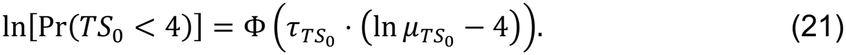

Furthermore, priors for growth rate *g* were chosen to be consistent with a mean tumor doubling time of 286 days (range 7–1282 days of 19 tumors).^24^ Semi-informative priors for the parameters were chosen as shown in Table 1. In particular, covariate effects *γ* were restricted to be positive.

**Table 1.** Model parameters. Estimates are reported as median (90% equal-tailed credible interval). Prior distribution parameterizations: Normal(*μ, τ*) *μ*: mean, *τ*: precision (reciprocal of variance). Lognormal(*μ, τ*) *μ*: typical value (exp(mean in log-space)), *τ*: precision (reciprocal of variance) in log-space. Gamma(*α, β*) *α*: shape, *β*: rate.

| **parameter** | **description** | **unit** | **prior** | **oral pain** | **dysphagia** |
|---|---|---|---|---|---|
| *b* | threshold: none-mild | — | Normal(0, 1) | -0.19 (-0.34, -0.0069) | -0.083 (-0.3, 0.27) |
|  | threshold: mild-moderate | — |  | 2.4 (2.2, 2.6) | 2 (1.8, 2.3) |
|  | threshold: moderate-severe | — |  | 4.5 (4.3, 4.7) | 3.6 (3.4, 4) |
| *γ* | covariate effect: oral cavity | — | Lognormal(0.1, 1) | 0.023 (0.012, 0.033) | 0.026 (0.021, 0.032) |
|  | covariate effect: buccal mucosa | — | Lognormal(0.1, 1) | 0.09 (0.078, 0.1) | — |
|  | covariate effect: sPCM | — | Lognormal(0.1, 1) | — | 0.051 (0.04, 0.065) |
|  | covariate effect: tumor size | 1/cm | Lognormal(0.1, 1) | 0.31 (0.24, 0.39) | 0.069 (0.026, 0.16) |
| *k<sub>r</sub>* | repair rate: oral cavity | 1/day | Lognormal(0.05, 1) | 0.0017 (0.00077, 0.0029) |  |
|  | repair rate: buccal mucosa | 1/day | Lognormal(0.05, 1) | 0.025 (0.018, 0.037) |  |
|  | repair rate: sPCM | 1/day | Lognormal(0.05, 1) | 0.03 (0.023, 0.041) |  |
| *μ<sub>TS<sub>0</sub></sub>* | initial tumor size: typical value | cm | Lognormal(5, 4) | 4.7 (4.4, 5.1) |  |
| *τ<sub>TS<sub>0</sub></sub>* | initial tumor size: precision | — | Gamma(7, 2) | 2.9 (1.8, 5) |  |
| *μ<sub>k<sub>g</sub></sub>* | tumor growth rate: typical value | 1/day | Lognormal(0.003, 4) | 0.0025 (0.0012, 0.005) |  |
| *τ<sub>k<sub>g</sub></sub>* | tumor growth rate: precision | — | Gamma(7, 2) | 3.3 (1.8, 5.7) |  |

Finally, to handle non-identifiability issues outlined in Section 3.2.1, we calibrated the model to both oral pain and dysphagia simultaneously.

#### 3.6.3 Goodness-of-fit

For each symptom *k* and timepoint *j*, we evaluate goodness-of-fit using a weighted sum of squared errors (*WSSE*_*jk*_) using the mean estimate for 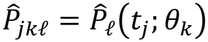 (Equation 2) for severity level *ℓ*:

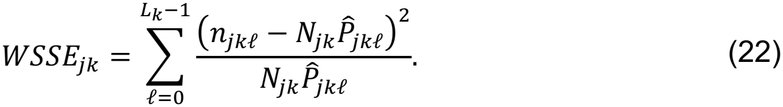

Pearson has shown that under the null hypothesis that 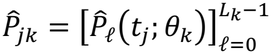 accurately represents the severity state distribution, *WSSE*_*jk*_ follows a chi-squared distribution with *L*_*k*_ − 1 degrees of freedom in the limit of large *N* number of patients. In this case, model adequacy can be measured by comparing the estimated *WSSE*_*jk*_ with the critical value of the chi-squared distribution evaluated at a significance level of *α*, which we set to 0.05.

### 3.7 Patient subgroup analysis: baseline tumor size & growth rate quantiles

To interrogate the effects of patient-specific baseline tumor size (*TS*_0_) and growth rate (*g*) on symptom dynamics, we subdivided patients into low (0–10%), medium (45– 55%), and high (90–100%) quantiles for each posterior sample of 398 patients according to either *TS*_0_ or *g*. The median symptom score *Ŝ* (Equation 3) for each posterior sample and quantile was then estimated. The 5th, 50th, and 95th percentiles were then estimated across all posterior samples *Ŝ*.

### 3.8 Simulating alternative fractionations

We simulate conventional fractionation as 70 Gy over 7 weeks in 35 fractions (2 Gy/fx). Dose delivered to each OAR is then taken as proportional to that delivered to the tumor. Proportions were derived from the median mean dose value reported in Table 1 in Van den Bosch, *et al*. In this case, the total (fractional) dose delivered to the oral cavity, buccal mucosa, and sPCM are 55 (1.57), 47 (1.34) and 62 (1.77) Gy, respectively. After calibrating the model, we also simulated two alternative fractionations commonly employed in clinical practice: hyper-fractionation (more fractions at smaller doses, allowing for greater total physical dose) and accelerated fractionation (extra dose per week, allowing for shorter treatment duration) (Table 2).^25^

**Table 2.** Alternative fractionation regimens.

| **fractionation** | **fractional dose (Gy)** | **number of fractions** | **total physical dose (Gy)** | **total BED (Gy)** | **frequency** | **duration (week)** |
|---|---|---|---|---|---|---|
| conventional | 2 | 35 | 70 | 84 | once per day,<br>5 days per week | 7 |
| hyper | 1.2 | 66 | 79.2 | 88.7 | twice per day,<br>5 days per week | 6.5 |
| accelerated | 2 | 35 | 70 | 84 | once per day,<br>6 days per week | 6 |

### 3.9 Statistical reporting

Finally, unless otherwise stated, estimates are given as median (90% equal-tailed credible interval).

## 4 Results

### 4.1 Model recapitulates population-level graded symptom dynamics

We first fit the model (Sections 3.1–3.5) to published population data (Section 3.6). The ordinal logistic model recapitulates well the observed acute exacerbation and subsequent long-term relaxation of symptoms to at-or-below baseline levels during follow-up as observed in the published dataset with good WSSE after 3 weeks (Figures 1, S1). While the calibrated model was able to describe an initial transient reduction of oral pain, it was unable to quantitatively capture the precise amount of reduction with WSSE above the critical value during the first half of RT. Furthermore, the model was unable to capture the initial transient reduction of dysphagia.

**Figure 1.**
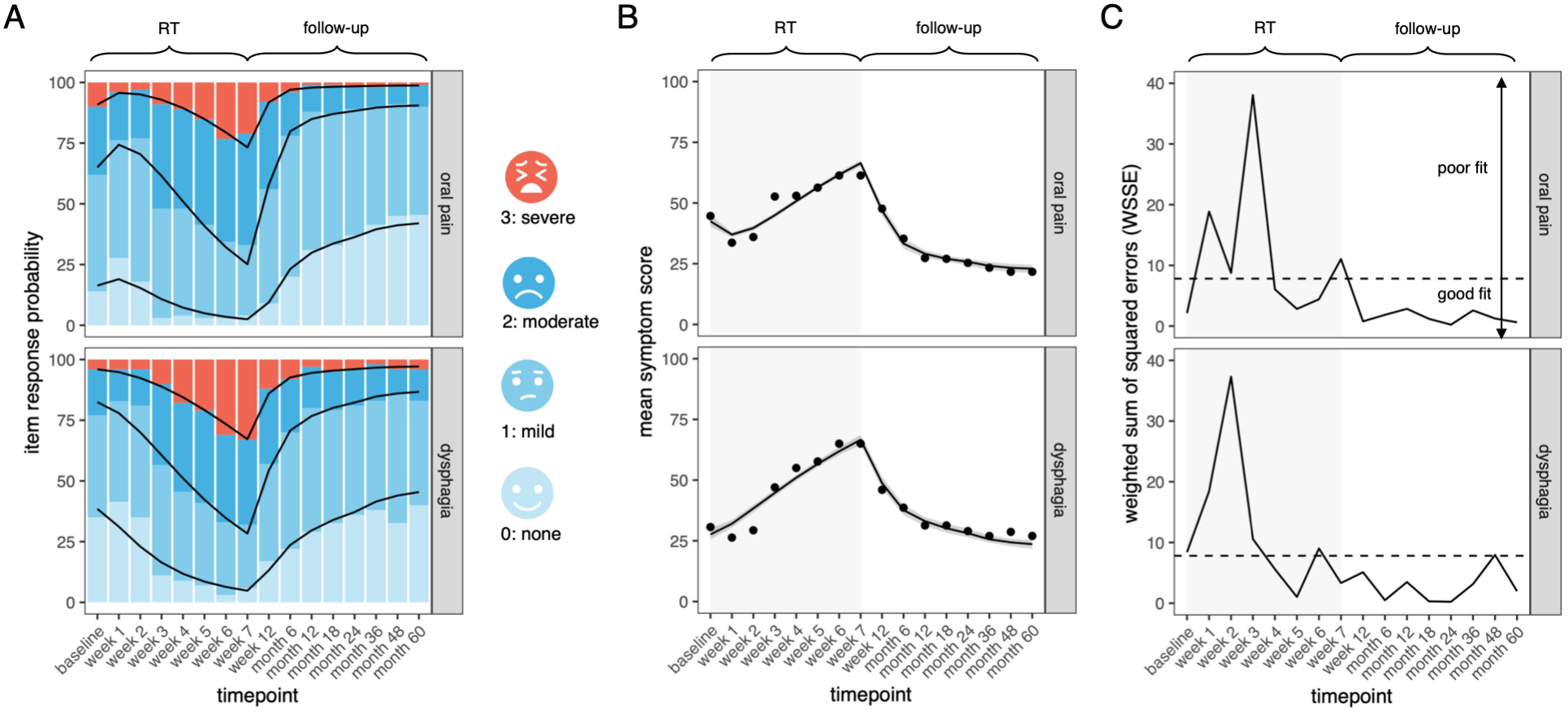
Model fits to population-level patient-reported outcomes. **A** Population-level item response probabilities over time with patient dropout. **B** Population-level mean symptom score dynamics with patient dropout. The colored bar chart denotes the published population-level data. The curve denotes the posterior median, and the shaded region denotes the 90% equal-tailed credible interval. **C** Goodness-of-fit metric weighted sum of squared errors (WSSE). The horizontal dashed line denotes the 95% critical value for the chi-squared distribution under the null hypothesis that the model accurately represents the data. Below (above) this threshold indicates good (poor) model fits to data.

### 4.2 Non-identifiability of normal tissue damage repair rates

Estimated parameter values are presented in Tables 1 and S1. Since the model was calibrated to both oral pain and dysphagia data jointly, thus overcoming the structural non-identifiability of normal tissue repair rates, we anticipated that the repair rates would be uniquely identified. However, this was not the case. Rather, we observed two distinct peaks (Figures S1–4). Interestingly, the peaks were not permutable as would have been the case if the model had been calibrated to either symptom alone. Furthermore, predicted symptom dynamics according to subgroup analyses and alternative fractionations were robust to normal tissue repair rate non-identifiability (not shown).

Whereas mode 1 repair rate estimates ranged across 1 order of magnitude (0.0017–0.030 day^-1^), mode 2 repair rate estimates ranged across 2 orders of magnitude (0.00061–0.032 day^-1^). Since the tissues being irradiated are all squamous mucosa, we expect tissue damage to repair at similar rates across OARs. For example, we expect ulcers in each OAR to heal at the same rate. For this reason, we focus our attention on mode 1 (Table 1).

Despite bimodal non-identifiability of normal tissue damage repair rates, parameters related to tumor size dynamics were unimodal (Figure S5). However, only the initial tumor size typical value 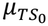 was identifiable. The posteriors of the other three population parameters were indistinguishable from their priors, rendering them non-identifiable (Figure S6).

### 4.3 Effects of baseline tumor size and growth rate on symptom dynamics

We then performed a subgroup analysis of simulated patients by baseline tumor size and tumor growth rate (Section 3.7). We found that patients with large tumors experienced acute relief of symptoms in the first half of RT compared with patients with small tumors, who experienced little to no acute relief in symptoms (Figures 2, S5). This is owing to a greater absolute reduction of tumor size for larger tumors than smaller tumors given the same survival fraction. However, during the second half of RT and follow-up, no difference in symptoms could be discerned between patients with large versus small tumors at baseline. By contrast, no difference in symptoms was discernable between patients with slow- versus fast-growing tumors during RT. However, during follow-up, patients with fast-growing tumors experienced exacerbation of symptoms upon recurrence.

**Figure 2.**
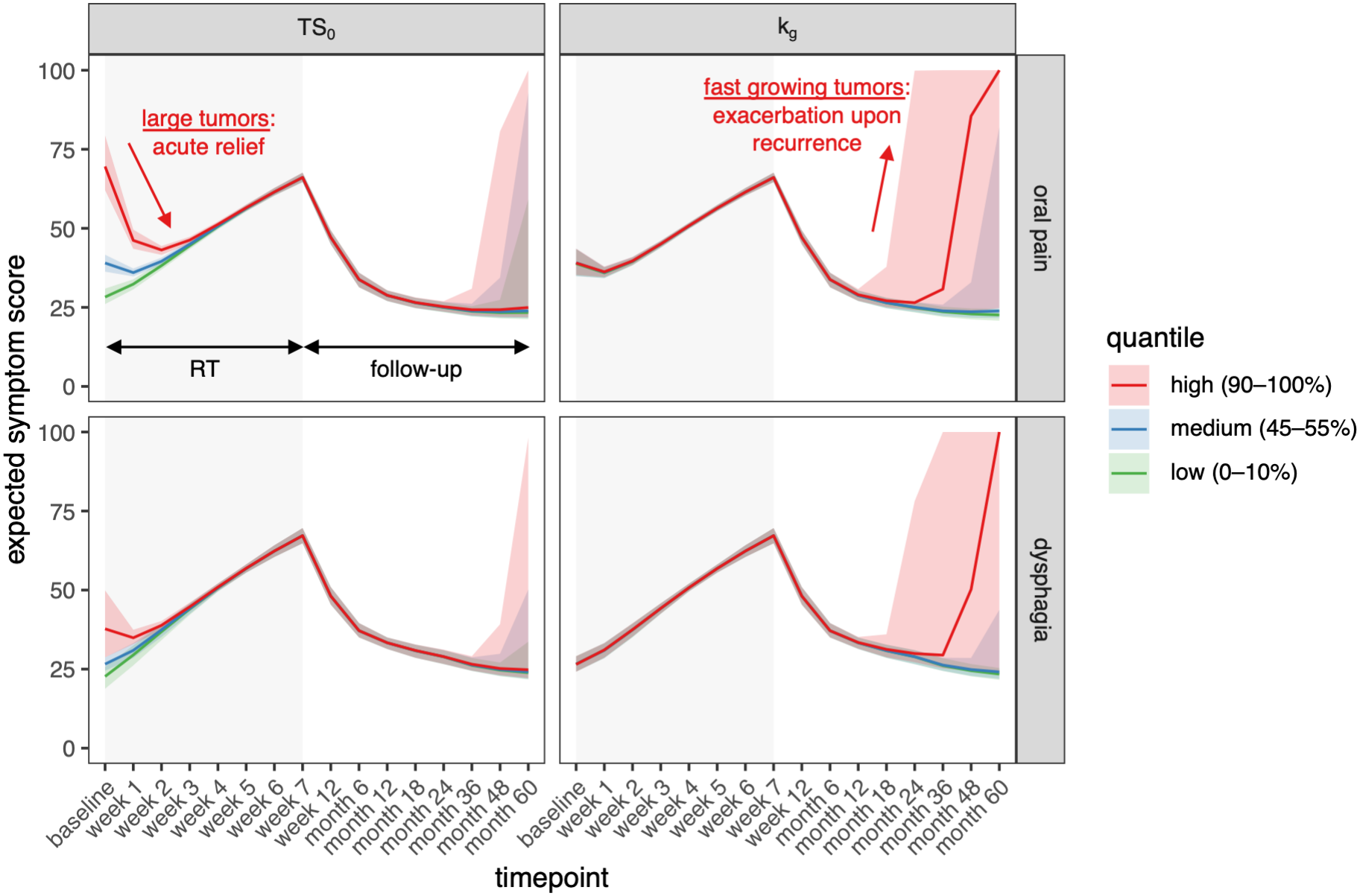
Effects of baseline tumor size and growth rate on symptom dynamics. Patient-specific expected symptom score dynamics without patient dropout grouped by low, medium, and high initial tumor size (*TS*_0_; left) and tumor growth rate (*k*_*g*_; right).

### 4.4 Alternative fractionation exacerbates acute symptoms with negligible impact on long-term symptoms

Finally, we simulated alternative fractionation regimens on simulated patients (Section 3.8). As expected, hyper-fractionation with greater total dose has the effect of exacerbating acute symptoms (Figure 3). Accelerated fractionation, which treats the tumor with the same dose in less time, likewise has the effect of exacerbating acute symptoms with less time for repair of normal tissue damage over the weekend. In fact, both alternative fractionation regimens have nearly identical exacerbation of symptoms compared with conventional RT. However, in both cases (hyper- and accelerated fractionation), these effects become negligible during follow-up with repair of normal tissue damage.

**Figure 3.**
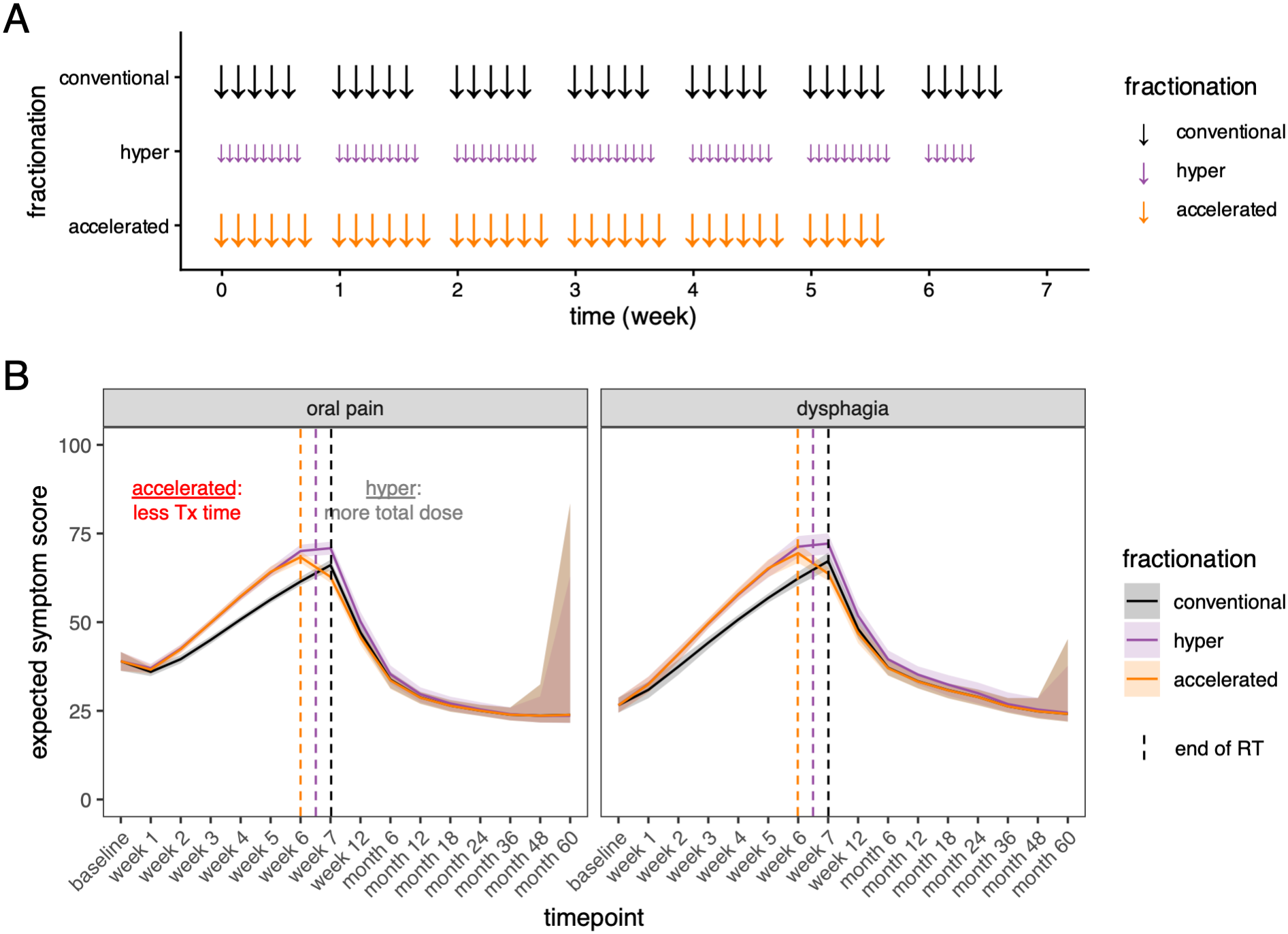
Alternative fractionation exacerbates acute symptoms with negligible impact on long-term symptoms. **A** Alternative fractionation regimens. **B** Patient-specific expected symptom score dynamics without patient dropout by fractionation regimen.

### 4.5 Hyper-fractionation delays time-to-recurrence, whereas accelerated fractionation has negligible impact on time-to-recurrence

Under the assumption of a linear-quadratic (LQ) dose-response model with exponential regrowth, TTR is dependent only on the number of fractions and fractional dose (Equations 16–17). For this reason, since both conventional and accelerated fractionation have the same number of fractions and fractional dose, they present identical TTR profiles with median TTR 6.7 (3.4–14.0) years. Median TTR for hyper-fractionation in these simulated patients was 7.2 (3.6–15.0) years. While the uncertainty estimates of median TTR are largely overlapping, we estimated the hazard ratio of hyper- vs. conventional fractionation on the same simulated patients to be 0.89 (0.81, 0.94).

## 5 Discussion

In this study, we calibrated an ordinal logistic model with tumor size and normal tissue damage as time-varying covariates to describe published population-level symptom dynamics in patients with HNC treated with RT. The model recapitulated well the features of the population-level symptom intensity profiles. Nevertheless, it was unable to quantitatively capture the precise amount of the transient reduction in the first half of RT. This is likely owing to the simplistic linear kinetics of normal tissue damage and repair considered here. Other non-linear damage and repair mechanisms should be explored in this context. For example, Hanin and Zaider previously developed a two-population model of normal tissue damage from RT and repair comprising normal and damaged cells with logistic growth.^26^ Additional mechanisms of the wound healing process can further be included, especially inflammation and proliferation of granulation tissue, which operate on the order of days to weeks.

After simulating alternative fractionations using our calibrated model, we found that hyper- and accelerated fractionation exacerbated acute symptoms with negligible impact on long-term symptoms. This is consistent with the Meta-Analysis of Radiotherapy in Carcinomas of Head and neck (MARCH), which found that alternative fractionations (hyper- and accelerated) had greater acute toxicities (e.g., mucositis, feeding tube), but no discernable difference in late toxicities.^25^ Furthermore, we found that hyper-fractionation—but not accelerated fractionation—led to a longer TTR, due to an increase in the total physical dose delivered. This is likewise consistent the MARCH study, which found that hyper-fractionation—but not accelerated fractionation—improves clinical outcomes, including OS, PFS, cancer mortality, local failure, and regional failure.^25^

All of the findings in this study were robust to normal tissue repair rate non-identifiability. However, in order to interrogate putative OAR-symptom relationships in the future using the model, normal tissue damage and repair kinetics will need to be uniquely identified. Non-identifiability issues may be due in part to our decision to simulate dose to OARs relative to that delivered to the tumor based on the reported median mean value. However, not every patient receives the same relative dose to a given OAR. In the absence of patient-specific dosing information, future iterations of the model should therefore account for the distribution of dose delivered to OARs. Another potential solution to the non-identifiability issue is to explore alternative mechanistic models of normal tissue damage and repair kinetics as outlined above. Finally, identification of biomarkers (e.g., molecular, radiomic) of normal tissue damage and repair of individual OARs could help to uniquely identify kinetic parameters.

Patient-specific symptom intensity likelihood profiles were found to homogenize during RT. This is owing to the homogeneous reduction in tumor size and negligible variability in normal tissue damage kinetics between patients. The robustness of this effect will need to be evaluated after accounting for inter-patient heterogeneity of tumor radiosensitivity and normal tissue damage and repair kinetics. Furthermore, patients with large tumors were found to experience acute relief of symptoms. Finally, symptoms were found to be sensitive to alternative fractionation for patients with large tumors after controlling for BED for a range of doses. However, RT has been found to disrupt the wound healing process of affected normal tissues even years after treatment. The effect of dose and fractionation should thus be accounted for in the normal tissue damage and repair kinetics.

We envision that in future iterations the model can be used as a tool for radiation oncologists to optimize RT to maximize tumor response while minimizing patient symptom burden. To achieve our long-term goal, the model will need to be calibrated and validated on patient-specific information. In this case, autocorrelation beyond that explained by time-varying covariates may need to be accounted for. This can be achieved by extending the current model into a minimal continuous-time Markov chain model by added a single parameter denoting the mean time equilibrium, which measures the strength of the autocorrelation (Markov property). Nevertheless, extending the model in this way will necessitate numerically solving a system ODEs for each symptom, thus drastically increase the computational complexity of the model, especially as the number of symptoms considered increases. This may render the Bayesian approach to parameter estimation intractable. Alternative approaches (e.g., maximum likelihood) should thus be explored, including implementation of the SAEM algorithm for hierarchical (mixed effects) models.

Furthermore, other symptoms of interest will need to be included as well. For example, in the case of the subset of HNC patients considered in this study, dry mouth, sticky saliva, trouble opening the mouth, and problems with senses of smell and taste are of particular interest. Causal relationships between symptoms (e.g., effects of the aforementioned symptoms on weight loss) as well as interventions (e.g., tube feeding, painkillers, nutrient supplementation) should also be considered.

Finally, many of the patients in the motivating data were treated by RT with or without concurrent chemotherapy (e.g., cisplatin, carboplatin), which acts as a radiosensitizer.^27^ However, this benefit comes at the cost of toxicities, including high-grade dysphagia.^28^ Furthermore, RT has been found to modulate the pharmacokinetics of cisplatin.^29^ Future iterations of the model should likewise account for these phenomena. However, not every patient is eligible for concurrent chemotherapy. Ineligible patients may instead receive EGFR inhibitors (e.g., cetuximab).^27^ Furthermore, other dosing strategies in RT include dose (de-) escalation^30^ and adaptive re-planning.^31,32^ Finally, other alternative therapeutics involve symptom management (e.g., prescription mouth wash, opioids, dietician, speech pathologist, psychologist). Future iterations of the model should allow for comparison of the above alternative therapeutic strategies.

## Data Availability

All data produced in the present study are available upon reasonable request to the authors.

https://ars.els-cdn.com/content/image/1-s2.0-S0360301621006568-mmc1.pdf

## 7 Supplementary tables

**Table S1.**
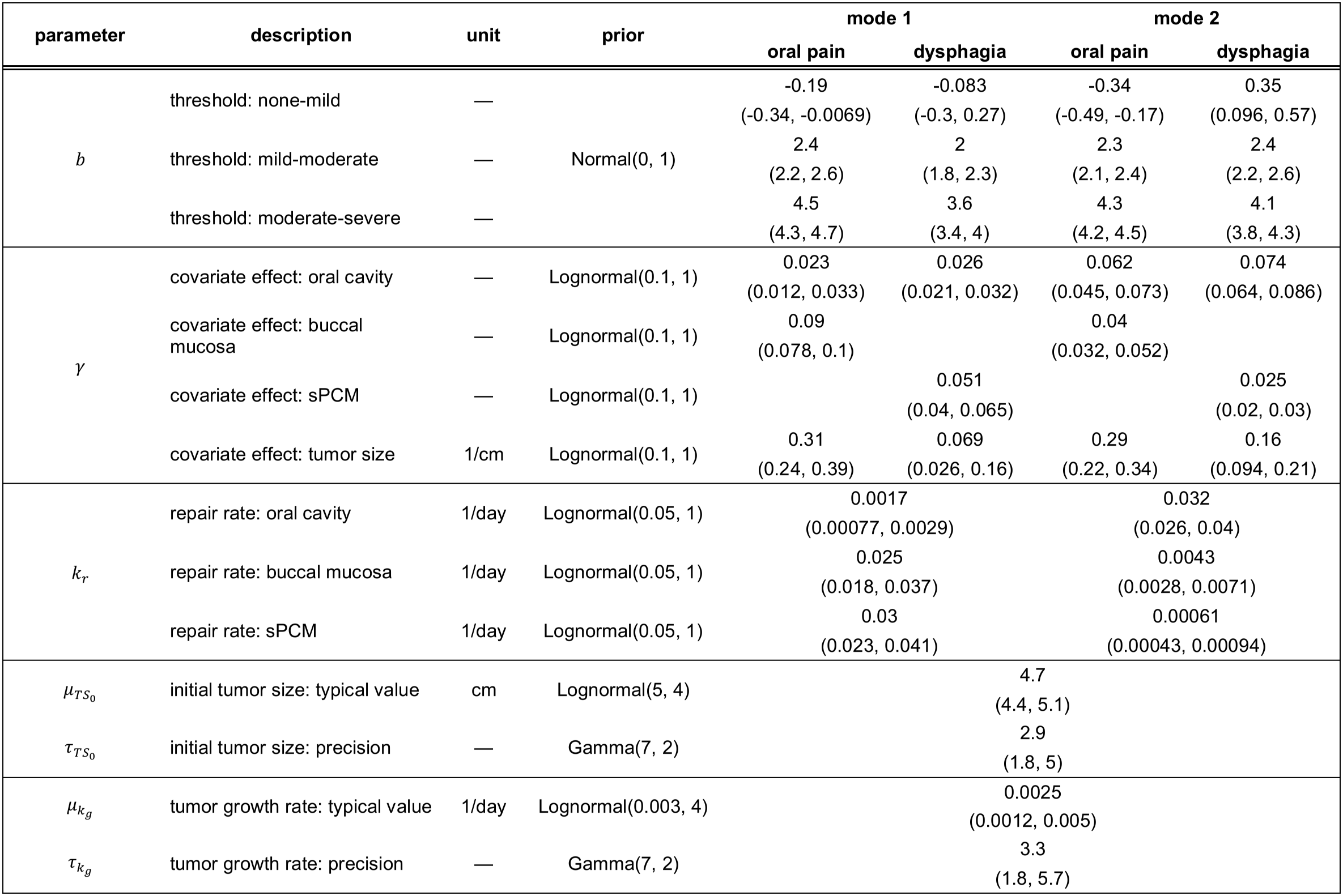
Model parameters and estimates. Estimates are reported as median (90% equal-tailed credible interval). Prior distribution parameterizations: Normal(*μ, τ*) *μ*: mean, *τ*: precision (reciprocal of variance). Lognormal(*μ, τ*) *μ*: typical value (exp(mean in log-space)), *τ*: precision (reciprocal of variance) in log-space. Gamma(*α, β*) *α*: shape, *β*: rate.

| **parameter** | **description** | **unit** | **prior** | **mode 1** |  | **mode 2** |  |
|  |  |  |  | **oral pain** | **dysphagia** | **oral pain** | **dysphagia** |
|---|---|---|---|---|---|---|---|
| *b* | threshold: none-mild | — | Normal(0, 1) | -0.19<br>(-0.34, -0.0069) | -0.083<br>(-0.3, 0.27) | -0.34<br>(-0.49, -0.17) | 0.35<br>(0.096, 0.57) |
|  | threshold: mild-moderate | — |  | 2.4<br>(2.2, 2.6) | 2<br>(1.8, 2.3) | 2.3<br>(2.1, 2.4) | 2.4<br>(2.2, 2.6) |
|  | threshold: moderate-severe | — |  | 4.5<br>(4.3, 4.7) | 3.6<br>(3.4, 4) | 4.3<br>(4.2, 4.5) | 4.1<br>(3.8, 4.3) |
| *γ* | covariate effect: oral cavity | — | Lognormal(0.1, 1) | 0.023<br>(0.012, 0.033) | 0.026<br>(0.021, 0.032) | 0.062<br>(0.045, 0.073) | 0.074<br>(0.064, 0.086) |
|  | covariate effect: buccal mucosa | — | Lognormal(0.1, 1) | 0.09<br>(0.078, 0.1) |  | 0.04<br>(0.032, 0.052) |  |
|  | covariate effect: sPCM | — | Lognormal(0.1, 1) |  | 0.051<br>(0.04, 0.065) |  | 0.025<br>(0.02, 0.03) |
|  | covariate effect: tumor size | 1/cm | Lognormal(0.1, 1) | 0.31<br>(0.24, 0.39) | 0.069<br>(0.026, 0.16) | 0.29<br>(0.22, 0.34) | 0.16<br>(0.094, 0.21) |
| *k*<sub>*r*</sub> | repair rate: oral cavity | 1/day | Lognormal(0.05, 1) | 0.0017<br>(0.00077, 0.0029) |  | 0.032<br>(0.026, 0.04) |  |
|  | repair rate: buccal mucosa | 1/day | Lognormal(0.05, 1) | 0.025<br>(0.018, 0.037) |  | 0.0043<br>(0.0028, 0.0071) |  |
|  | repair rate: sPCM | 1/day | Lognormal(0.05, 1) | 0.03<br>(0.023, 0.041) |  | 0.00061<br>(0.00043, 0.00094) |  |
| *μ*<sub>*TS*<sub>0</sub></sub> | initial tumor size: typical value | cm | Lognormal(5, 4) | 4.7<br>(4.4, 5.1) |  |  |  |
| *τ*<sub>*TS*<sub>0</sub></sub> | initial tumor size: precision | — | Gamma(7, 2) | 2.9<br>(1.8, 5) |  |  |  |
| *μ*<sub>*k*<sub>*g*</sub></sub> | tumor growth rate: typical value | 1/day | Lognormal(0.003, 4) | 0.0025<br>(0.0012, 0.005) |  |  |  |
| *τ*<sub>*k*<sub>*g*</sub></sub> | tumor growth rate: precision | — | Gamma(7, 2) | 3.3<br>(1.8, 5.7) |  |  |  |

## 8 Supplementary figures

**Figure S1.**
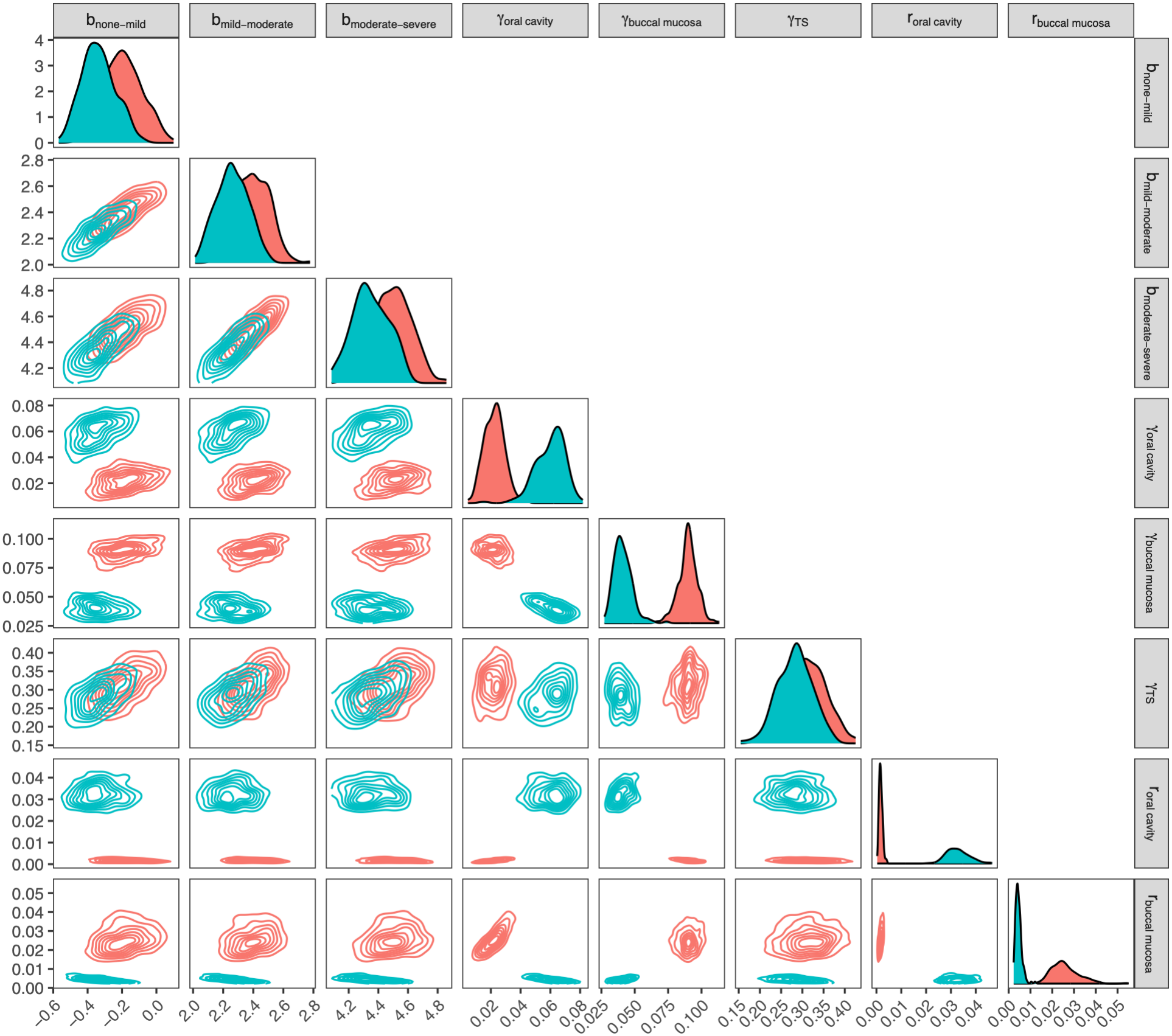
Oral pain parameters pairs plots.

**Figure S2.**
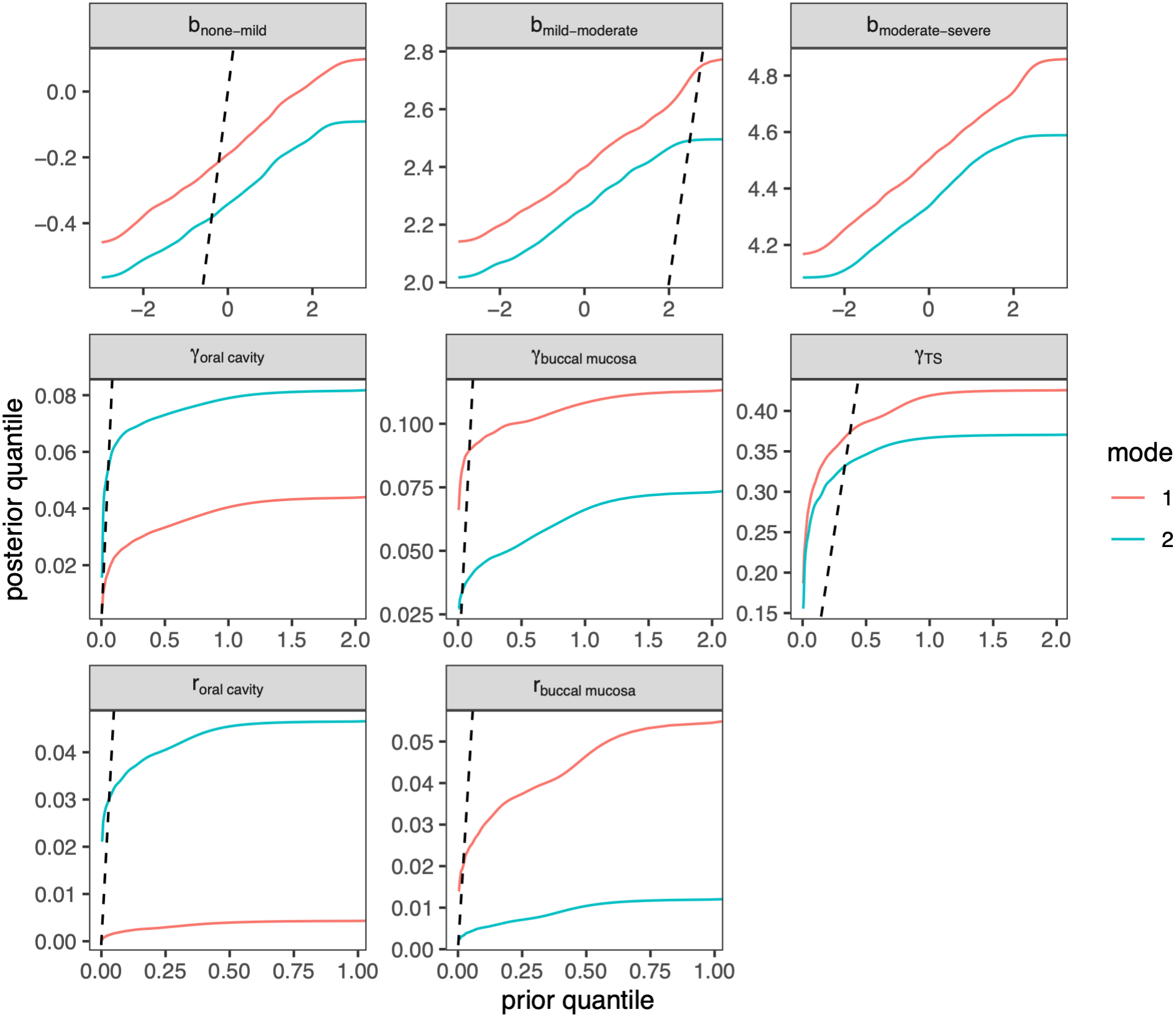
Oral pain parameters qq plots.

**Figure S3.**
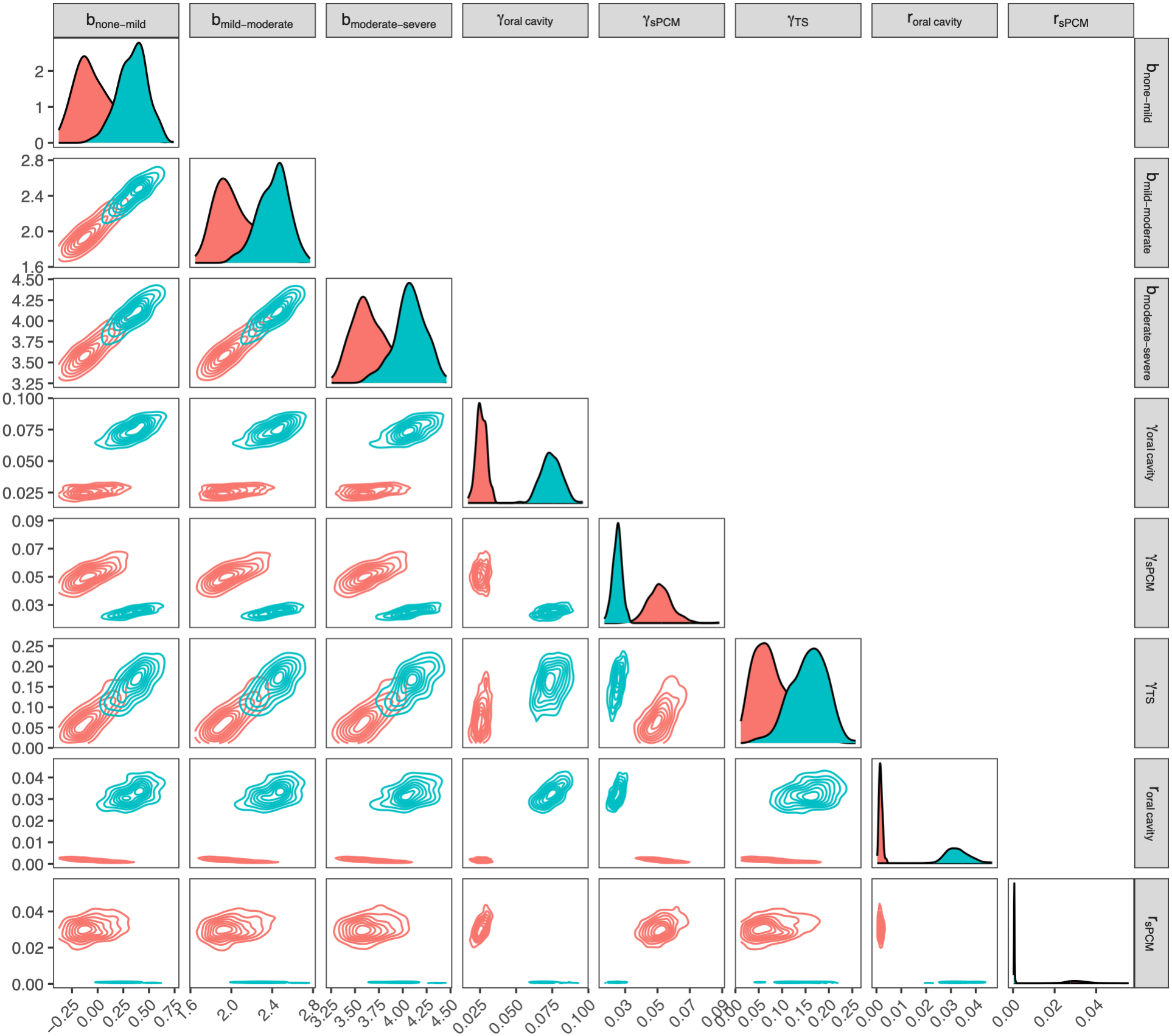
Dysphagia parameters pairs plots.

**Figure S4.**
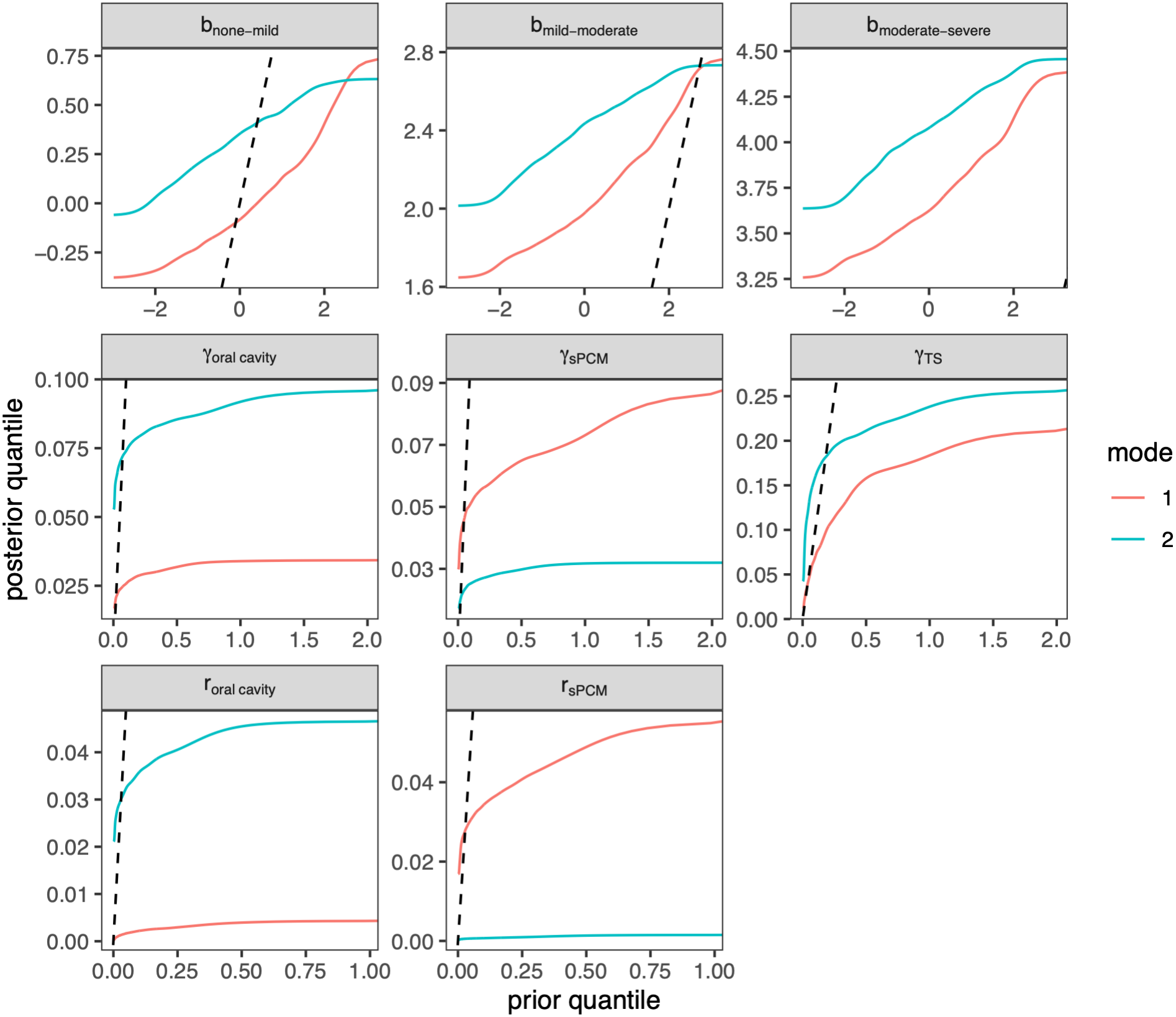
Dysphagia parameters qq plots.

**Figure S5.**
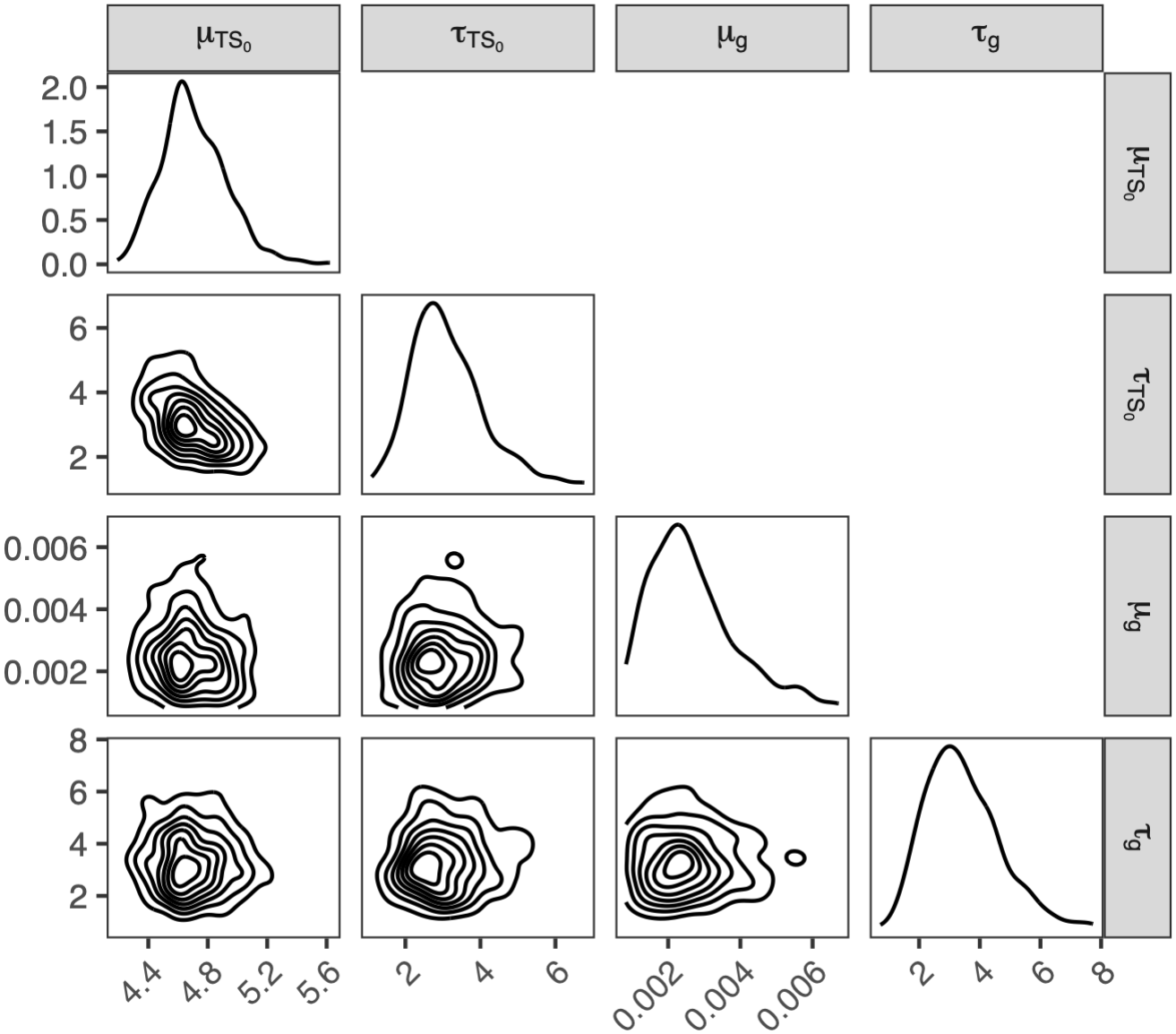
Tumor size parameters pairs plots.

**Figure S6.**
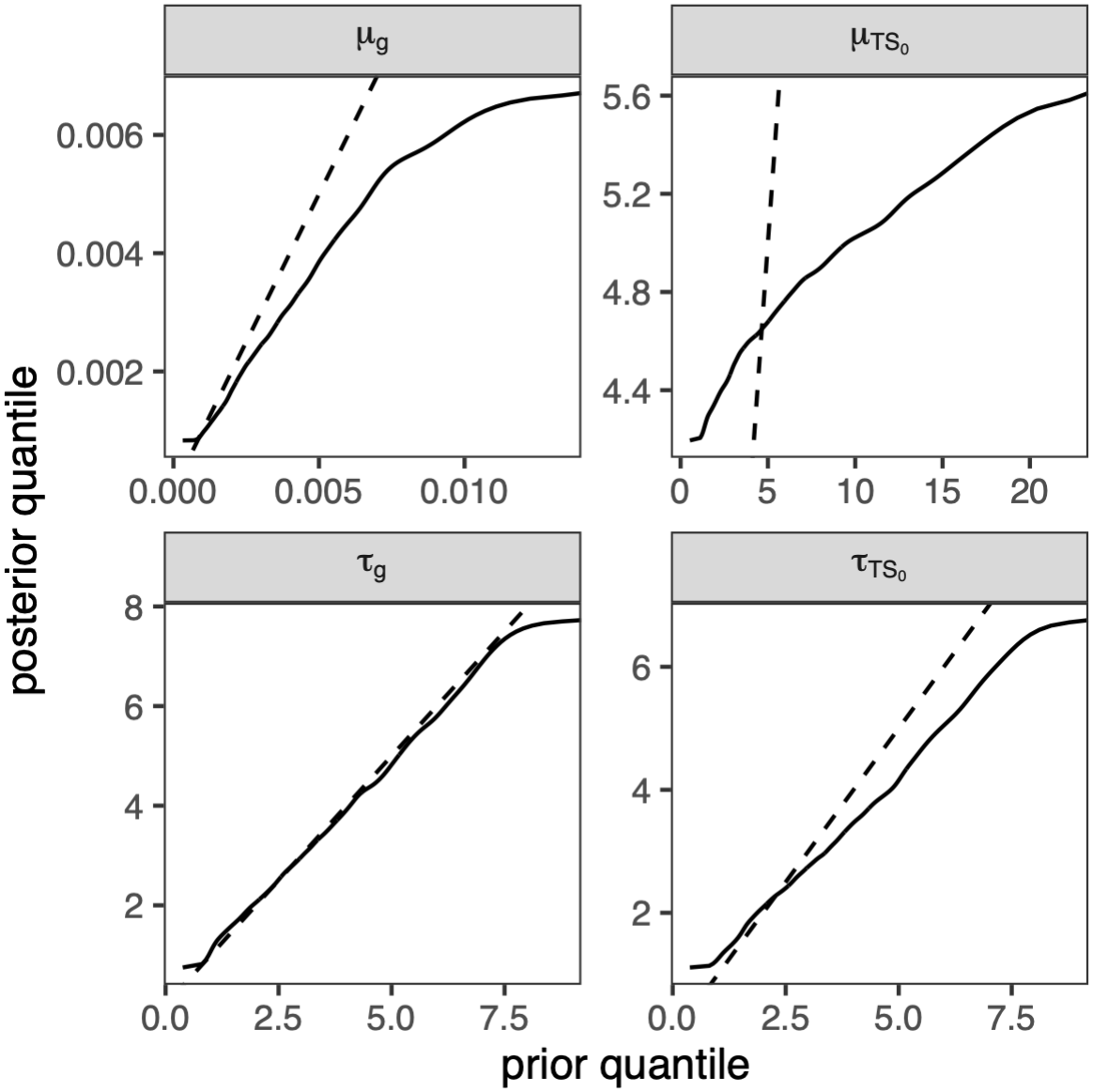
Tumor size parameters qq plots.

## References

1. Baskar R, Lee KA, Yeo R, Yeoh KW. Cancer and radiation therapy: Current advances and future directions. Int J Med Sci. 2012;9(3). doi:10.7150/ijms.3635

2. Ratko T, Douglas GW, Souza J De, Belinson SE, Aronson N. Radiotherapy Treatments for Head and Neck Cancer Update. Effective Health Care Program: Comparative Effectiveness Review. 2014;144(144).

3. Van den Bosch L, van der Schaaf A, van der Laan HP, et al. Comprehensive toxicity risk profiling in radiation therapy for head and neck cancer: A new concept for individually optimised treatment. Radiotherapy and Oncology. 2021;157:147–154. doi:10.1016/j.radonc.2021.01.024

4. de Vette SPM, van Rijn-Dekker MI, Van den Bosch L, et al. Evaluation of a comprehensive set of normal tissue complication probability models for patients with head and neck cancer in an international cohort. Oral Oncol. 2025;163:107224. doi:10.1016/j.oraloncology.2025.107224

5. Atkinson TM, Li Y, Coffey CW, et al. Reliability of adverse symptom event reporting by clinicians. Quality of Life Research. 2012;21(7). doi:10.1007/s11136-011-0031-4

6. Basch E. The Missing Voice of Patients in Drug-Safety Reporting. New England Journal of Medicine. 2010;362(10). doi:10.1056/nejmp0911494

7. Fromme EK, Eilers KM, Mori M, Hsieh YC, Beer TM. How accurate is clinician reporting of chemotherapy adverse effects? A comparison with patient-reported symptoms from the Quality-of-Life Questionnaire C30. Journal of Clinical Oncology. 2004;22(17). doi:10.1200/JCO.2004.03.025

8. Pakhomov S V., Jacobsen SJ, Chute CG, Roger VL. Agreement between patient-reported symptoms and their documentation in the medical record. American Journal of Managed Care. 2008;14(8).

9. Basch E, Reeve BB, Mitchell SA, et al. Development of the national cancer institute’s patient-reported outcomes version of the common terminology criteria for adverse events (PRO-CTCAE). J Natl Cancer Inst. 2014;106(9). doi:10.1093/jnci/dju244

10. Dueck AC, Mendoza TR, Mitchell SA, et al. Validity and reliability of the us national cancer institute’s patient-reported outcomes version of the common terminology criteria for adverse events (PRO-CTCAE). JAMA Oncol. 2015;1(8). doi:10.1001/jamaoncol.2015.2639

11. Cella DF, Tulsky DS, Gray G, et al. The Functional Assessment of Cancer Therapy scale: development and validation of the general measure. Journal of Clinical Oncology. 1993;11(3):570–579. doi:10.1200/JCO.1993.11.3.570

12. Bjordal K, De Graeff A, Fayers PM, et al. A 12 country field study of the EORTC QLQ-C30 (version 3.0) and the head and neck cancer specific module (EORTC QLQ-H and N35) in head and neck patients. Eur J Cancer. 2000;36(14). doi:10.1016/S0959-8049(00)00186-6

13. D’Antonio LL, Zimmerman GJ, Cella DF, Long SA. Quality of life and functional status measures in patients with head and neck cancer. Archives of Otolaryngology -Head and Neck Surgery. 1996;122(5). doi:10.1001/archotol.1996.01890170018005

14. Singer S, Amdal CD, Hammerlid E, et al. International validation of the revised European Organisation for Research and Treatment of Cancer Head and Neck Cancer Module, the EORTC QLQ-HN43: Phase IV. Head Neck. 2019;41(6):1725–1737. doi:10.1002/hed.25609

15. Gharzai LA, Mierzwa ML, Peipert JD, et al. Monitoring Adverse Effects of Radiation Therapy in Patients with Head and Neck Cancer: The FACT-HN-RAD Patient-Reported Outcome Measure. JAMA Otolaryngol Head Neck Surg. 2023;149(10). doi:10.1001/jamaoto.2023.2177

16. Van den Bosch L, van der Laan HP, van der Schaaf A, et al. Patient-Reported Toxicity and Quality-of-Life Profiles in Patients With Head and Neck Cancer Treated With Definitive Radiation Therapy or Chemoradiation. Int J Radiat Oncol Biol Phys. 2021;111(2). doi:10.1016/j.ijrobp.2021.05.114

17. Lyman JT, Wolbarst AB. Optimization of radiation therapy, III: A method of assessing complication probabilities from dose-volume histograms. International Journal of Radiation Oncology*Biology*Physics. 1987;13(1):103–109. doi:10.1016/0360-3016(87)90266-5

18. Kutcher GJ, Burman C. Calculation of complication probability factors for non-uniform normal tissue irradiation: The effective volume method gerald. International Journal of Radiation Oncology*Biology*Physics. 1989;16(6):1623–1630. doi:10.1016/0360-3016(89)90972-3

19. Wordenskjold Stougaard S, Zukauskaite R, Röttger R, et al. Impact of GTV-CTV margin and other predictors on radiation-induced dysphagia in head and neck cancer patients from DAHANCA group. Acta Oncol (Madr). 2025;64:1253–1261. doi:10.2340/1651-226X.2025.44021

20. Fowler JF. The linear-quadratic formula and progress in fractionated radiotherapy. British Journal of Radiology. 1989;62(740). doi:10.1259/0007-1285-62-740-679

21. van Leeuwen CM, Oei AL, Crezee J, et al. The alfa and beta of tumours: a review of parameters of the linear-quadratic model, derived from clinical radiotherapy studies. Radiation Oncology. 2018;13(1):96. doi:10.1186/s13014-018-1040-z

22. Betancourt MJ, Byrne S, Livingstone S, Girolami M. The Geometric Foundations of Hamiltonian Monte Carlo. Published online October 19, 2014.

23. Deschler DG, Moore MG, Smith R V. Quick Reference Guide to TNM Staging of Head and Neck Cancer and Neck Dissection Classification, 4th ed. American Academy O Otolaryngology -Head and neck surgery. 2014;Fourth edi.

24. Delahaut G, Témam S, Ambroise J, Tao Y, Janot F, Van der Vorst S. Prognostic impact of tumor growth velocity in head and neck squamous cell carcinoma treated by radiotherapy: A pilot study. Head Neck. 2019;41(9). doi:10.1002/hed.25789

25. Lacas B, Bourhis J, Overgaard J, et al. Role of radiotherapy fractionation in head and neck cancers (MARCH): an updated meta-analysis. Lancet Oncol. 2017;18(9). doi:10.1016/S1470-2045(17)30458-8

26. Hanin L, Zaider M. A mechanistic description of radiation-induced damage to normal tissue and its healing kinetics. Phys Med Biol. 2013;58(4). doi:10.1088/0031-9155/58/4/825

27. Wicker CA, Petery T, Dubey P, Wise-Draper TM, Takiar V. Improving Radiotherapy Response in the Treatment of Head and Neck Cancer. Crit Rev Oncog. 2022;27(2):73–84. doi:10.1615/CritRevOncog.2022044635

28. De Castro G, Snitcovsky IML, Gebrim EMMS, et al. High-dose cisplatin concurrent to conventionally delivered radiotherapy is associated with unacceptable toxicity in unresectable, non-metastatic stage IV head and neck squamous cell carcinoma. European Archives of Oto-Rhino-Laryngology. 2007;264(12). doi:10.1007/s00405-007-0395-9

29. Hsieh CH, Hou ML, Chiang MH, et al. Head and neck irradiation modulates pharmacokinetics of 5-fluorouracil and cisplatin. J Transl Med. 2013;11(1). doi:10.1186/1479-5876-11-231

30. Zahid MU, Mohamed ASR, Caudell JJ, et al. Dynamics-adapted radiotherapy dose (Dard) for head and neck cancer radiotherapy dose personalization. J Pers Med. 2021;11(11). doi:10.3390/jpm11111124

31. Zahid MU, Enderling H. Modeling Tumor Recurrence to Enable Adaptive Radiation Fractionation in Head and Neck Cancer. International Journal of Radiation Oncology*Biology*Physics. 2025;123(1). doi:10.1016/j.ijrobp.2025.06.3288

32. Scott E, Zahid MU, Caudell JJ, Torres-Roca JF, Enderling H. Adaptive Radiation Fractionation in Head and Neck Cancer through Modeling Tumor Volume Dynamics. International Journal of Radiation Oncology*Biology*Physics. 2024;120(2). doi:10.1016/j.ijrobp.2024.07.1439

