## Supplementary figures and images for "A mathematical model of patient symptom severity dynamics in head and neck cancer treated with radiotherapy"

### Figure S1

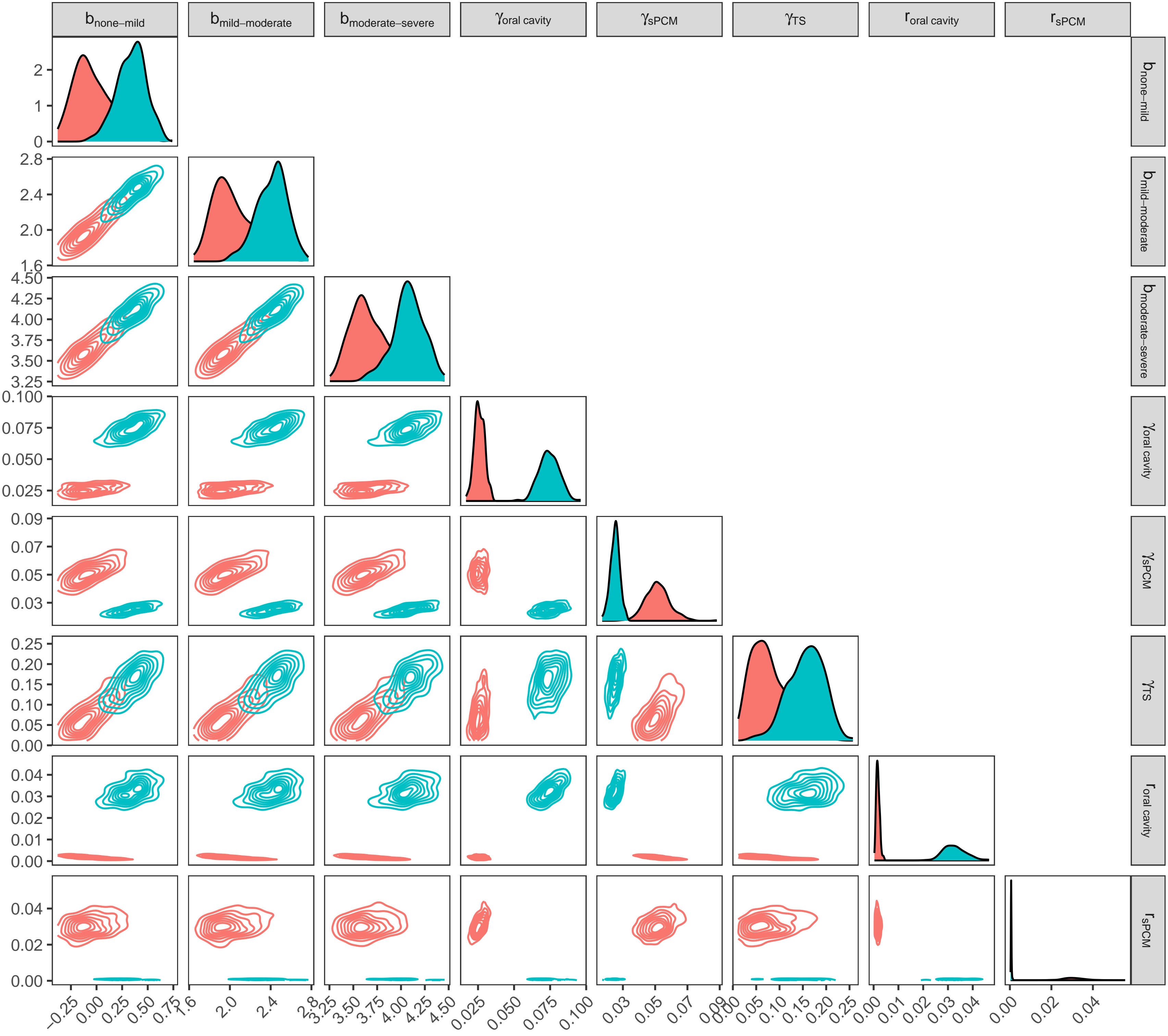

$b_{none–mild}$
$b_{mild–moderate}$
$b_{moderate–severe}$
$γ_{oral cavity}$
$γ_{sPCM}$
$γ_{TS}$
$r_{oral cavity}$
$r_{sPCM}$
$b_{none–mild}$
$b_{mild–moderate}$
$b_{moderate–severe}$
$γ_{oral cavity}$
$γ_{sPCM}$
$γ_{TS}$
$r_{oral cavity}$
$r_{sPCM}$
2
1
0
2.8
2.4
2.0
1.6
4.50
4.25
4.00
3.75
3.50
3.25
0.100
0.075
0.050
0.025
0.09
0.07
0.05
0.03
0.25
0.20
0.15
0.10
0.05
0.00
0.04
0.03
0.02
0.01
0.00
0.04
0.02
0.00
−0.25 0.00 0.25 0.50 0.75
1.6 2.0 2.4 2.8
3.25 3.50 3.75 4.00 4.25 4.50
0.025 0.050 0.075 0.100
0.03 0.05 0.07 0.09
0.00 0.05 0.10 0.15 0.20 0.25
0.00 0.01 0.02 0.03 0.04
0.00 0.02 0.04

### Figure S2

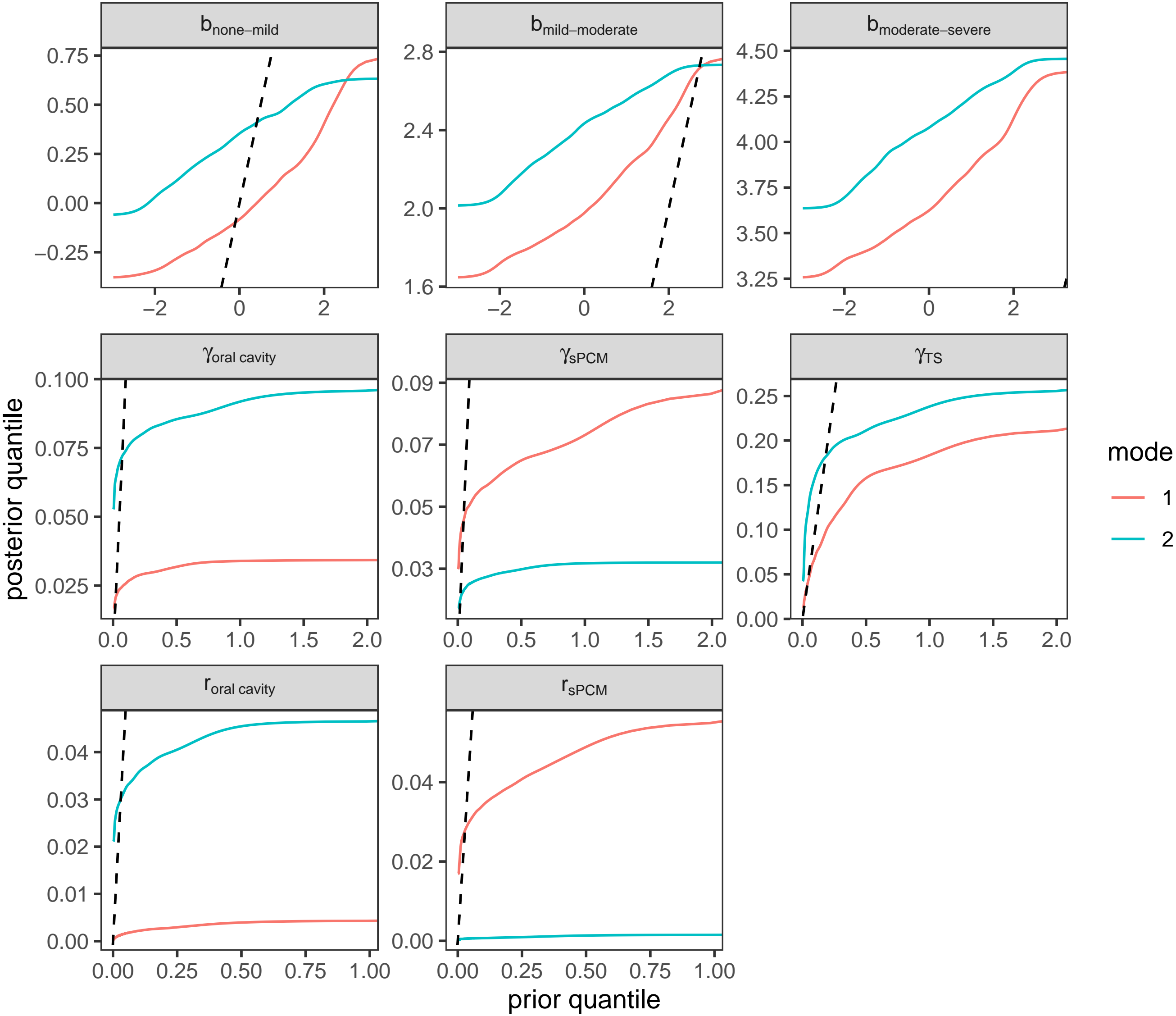

posterior quantile
prior quantile
$b_{\text{none–mild}}$
0.75
0.50
0.25
0.00
−0.25
−2 0 2
$b_{\text{mild–moderate}}$
2.8
2.4
2.0
1.6
−2 0 2
$b_{\text{moderate–severe}}$
4.50
4.25
4.00
3.75
3.50
3.25
−2 0 2
$\gamma_{\text{oral cavity}}$
0.100
0.075
0.050
0.025
0.0 0.5 1.0 1.5 2.0
$\gamma_{\text{sPCM}}$
0.09
0.07
0.05
0.03
0.0 0.5 1.0 1.5 2.0
$\gamma_{\text{TS}}$
0.25
0.20
0.15
0.10
0.05
0.00
0.0 0.5 1.0 1.5 2.0
$r_{\text{oral cavity}}$
0.04
0.03
0.02
0.01
0.00
0.00 0.25 0.50 0.75 1.00
$r_{\text{sPCM}}$
0.04
0.02
0.00
0.00 0.25 0.50 0.75 1.00
mode
1
2

### Figure S3

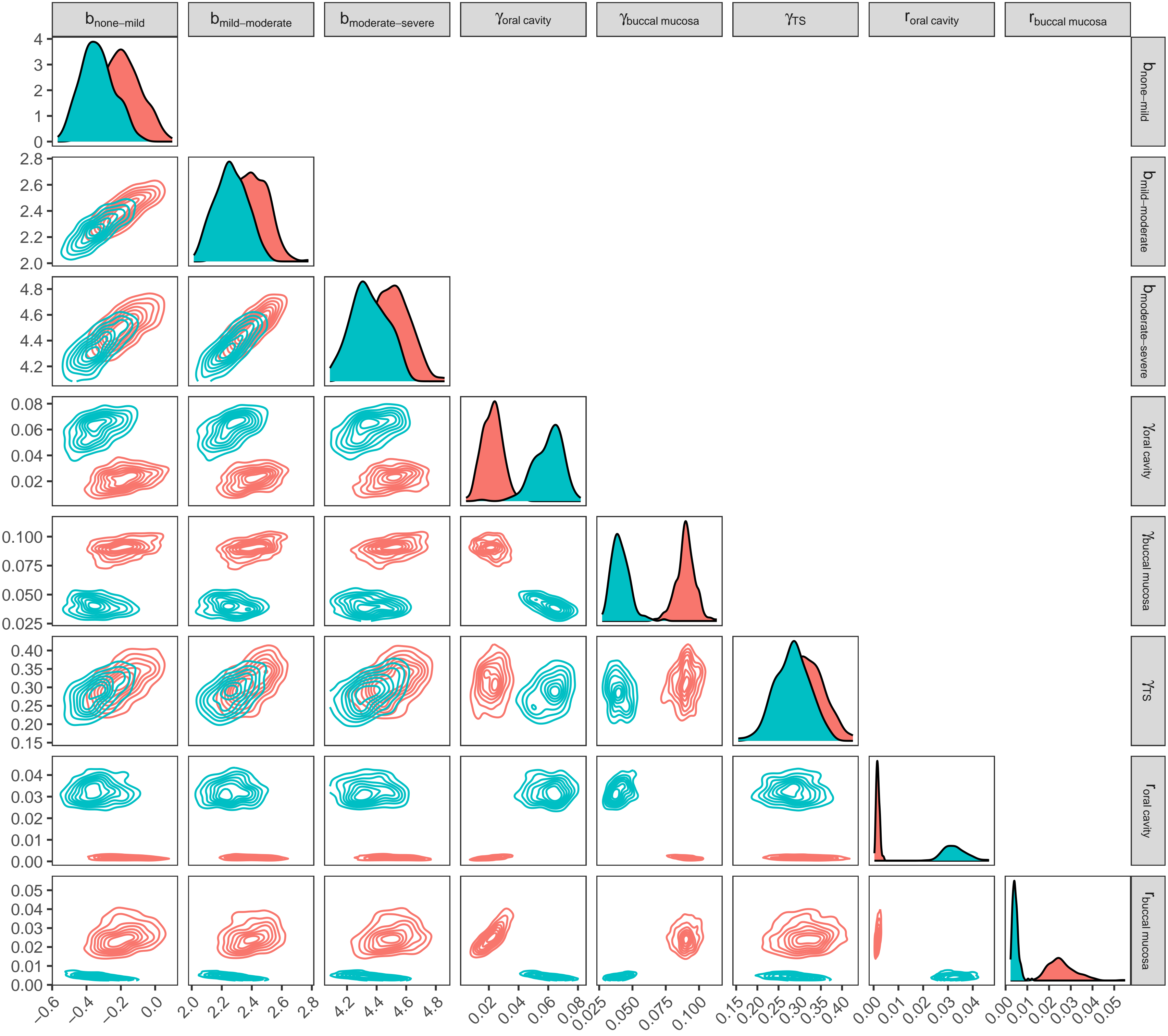

$b_{none–mild}$
$b_{mild–moderate}$
$b_{moderate–severe}$
$\gamma_{oral cavity}$
$\gamma_{buccal mucosa}$
$\gamma_{TS}$
$r_{oral cavity}$
$r_{buccal mucosa}$
4 3 2 1 0
$b_{none–mild}$
2.8 2.6 2.4 2.2 2.0
$b_{mild–moderate}$
4.8 4.6 4.4 4.2
$b_{moderate–severe}$
0.08 0.06 0.04 0.02
$\gamma_{oral cavity}$
0.100 0.075 0.050 0.025
$\gamma_{buccal mucosa}$
0.40 0.35 0.30 0.25 0.20 0.15
$\gamma_{TS}$
0.04 0.03 0.02 0.01 0.00
$r_{oral cavity}$
0.05 0.04 0.03 0.02 0.01 0.00
$r_{buccal mucosa}$
−0.6 −0.4 −0.2 0.0
2.0 2.2 2.4 2.6 2.8
4.2 4.4 4.6 4.8
0.02 0.04 0.06 0.08
0.025 0.050 0.075 0.100
0.15 0.20 0.25 0.30 0.35 0.40
0.00 0.01 0.02 0.03 0.04
0.00 0.01 0.02 0.03 0.04 0.05

### Figure S4

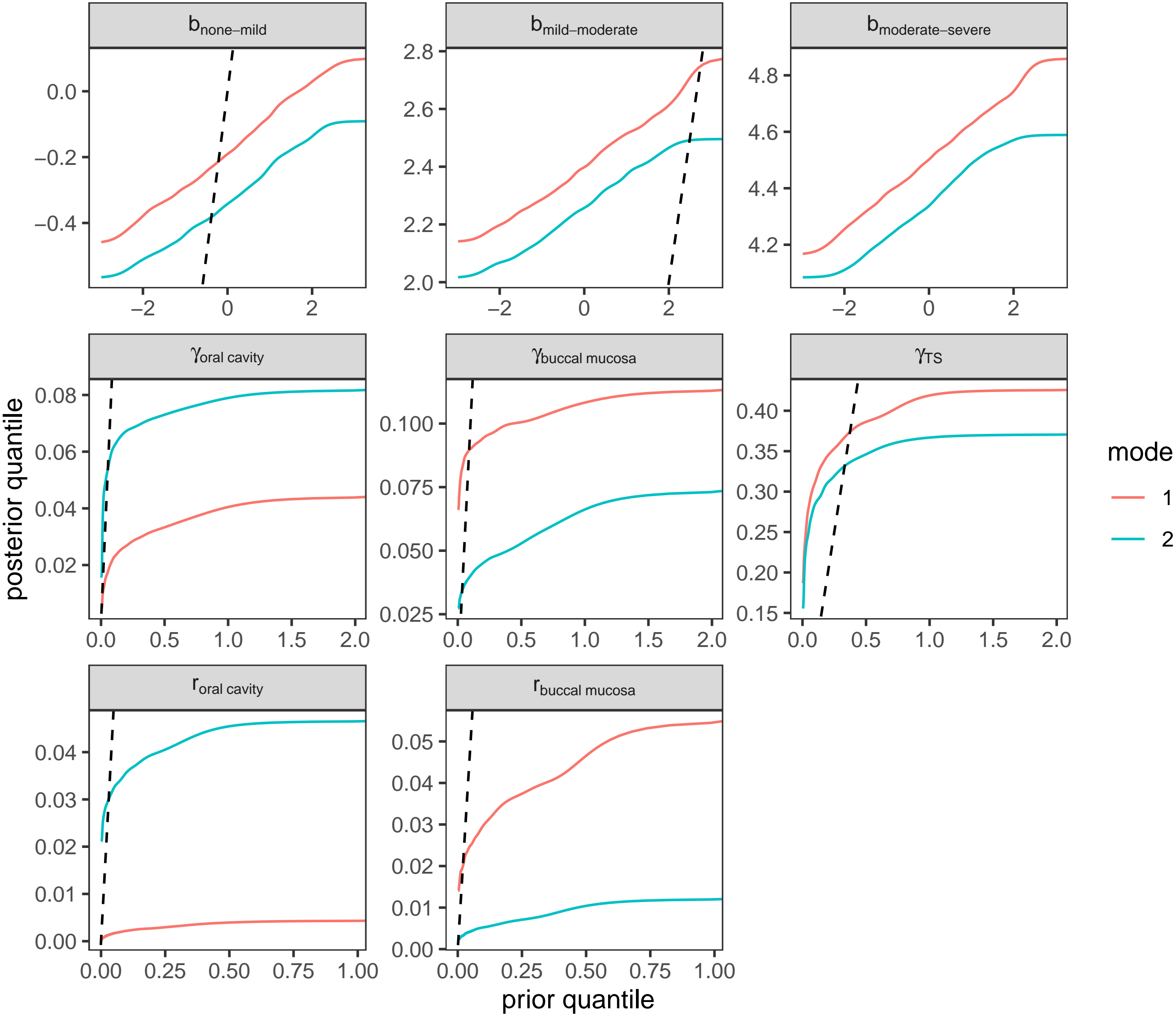

posterior quantile
prior quantile
$b_{none-mild}$
0.0
−0.2
−0.4
−2 0 2
$b_{mild-moderate}$
2.8
2.6
2.4
2.2
2.0
−2 0 2
$b_{moderate-severe}$
4.8
4.6
4.4
4.2
−2 0 2
$\gamma_{oral\ cavity}$
0.08
0.06
0.04
0.02
0.0 0.5 1.0 1.5 2.0
$\gamma_{buccal\ mucosa}$
0.100
0.075
0.050
0.025
0.0 0.5 1.0 1.5 2.0
$\gamma_{TS}$
0.40
0.35
0.30
0.25
0.20
0.15
0.0 0.5 1.0 1.5 2.0
$r_{oral\ cavity}$
0.04
0.03
0.02
0.01
0.00
0.00 0.25 0.50 0.75 1.00
$r_{buccal\ mucosa}$
0.05
0.04
0.03
0.02
0.01
0.00
0.00 0.25 0.50 0.75 1.00
mode
1
2

### Figure S5

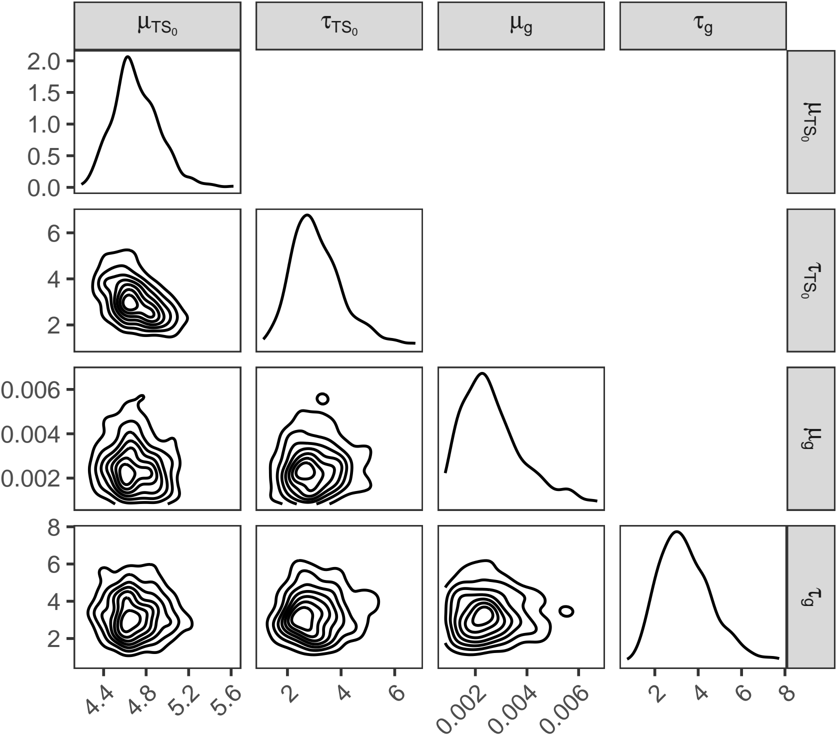

$\mu_{TS_0}$
$\tau_{TS_0}$
$\mu_g$
$\tau_g$
2.0
1.5
1.0
0.5
0.0
$\mu_{TS_0}$
6
4
2
$\tau_{TS_0}$
0.006
0.004
0.002
$\mu_g$
8
6
4
2
$\tau_g$
4.4
4.8
5.2
5.6
2
4
6
0.002
0.004
0.006
2
4
6
8

### Figure S6

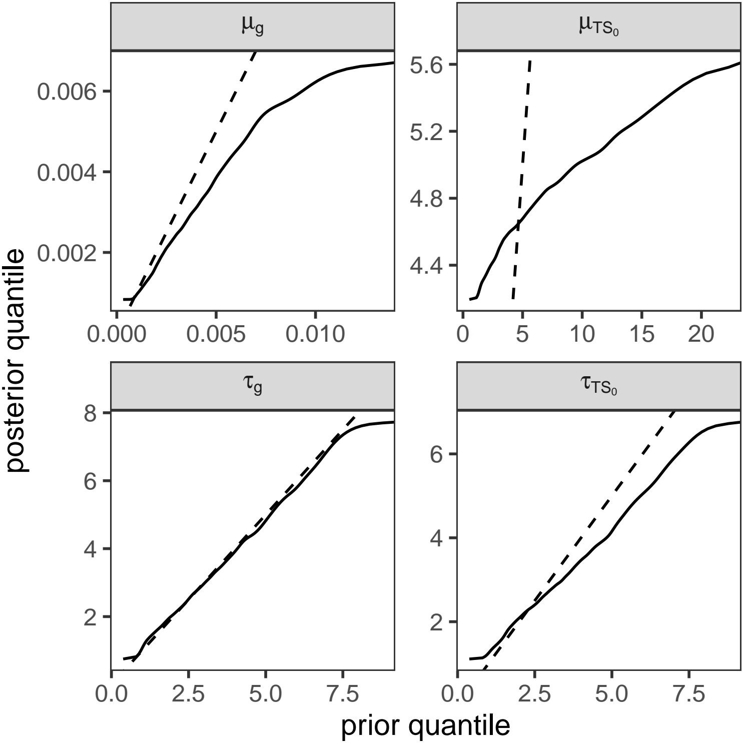

posterior quantile
$\mu_g$
0.006
0.004
0.002
0.000
0.005
0.010
$\mu_{TS_0}$
5.6
5.2
4.8
4.4
0
5
10
15
20
$\tau_g$
8
6
4
2
0.0
2.5
5.0
7.5
$\tau_{TS_0}$
6
4
2
0.0
2.5
5.0
7.5
prior quantile
